# What adolescents need to know about vaping to make informed health decisions: experts’ and professionals’ perspectives

**DOI:** 10.64898/2026.12.23.26371381

**Authors:** Siv Hilde Berg, Kristine Stifjell, Bente Schøning, Kristin Benjaminsen Borch, Therese Haugdahl Nøst, Jo Røislien, Torkjel M Sandanger

## Abstract

**Background:** Health communication has paid little attention to what knowledge adolescents need to make informed decisions about vaping-related health risks. According to the mental model’s approach to risk communication this knowledge is a vital to design effective interventions. This study explores experts’ and professionals’ perspectives on the knowledge and understanding adolescents require when evaluating health risks related to vaping.

**Methods:** We conducted a qualitative interview study with 12 experts and professionals representing medical research, toxicology, nicotine and drug research, public health, psychology, adolescent services, and youth-support professions.

**Results:** Thematic analysis identified four themes reflecting the knowledge and understanding considered necessary for informed decision-making about vaping. The first, *well-established facts*, concerned nicotine dependence and immediate respiratory effects. The second, *complexities*, addressed how risks depend on interactions between product characteristics, patterns of use, individual biological sensitivity, and inhalation of flavouring agents. The third, *uncertainties*, distinguished between scientific uncertainty about health effects, ambiguity concerning long-term consequences, and product-composition uncertainty arising from unregulated products and unknown ingredients. The fourth, *appropriate reference points*, highlighted the importance of comparing vaping with non-use rather than smoking, while considering the potential benefits of a nicotine-free lifestyle. Experts also emphasized that risk communication should be balanced, evidence-based, and support adolescents’ critical reflection on vaping-related risks.

**Conclusions:** Experts and professionals perceive that informed decision-making about vaping requires not only knowledge of established facts, but also an understanding of the complexities, uncertainties, and reference points used to interpret risk information. These distinct dimensions of knowledge and understanding may contribute differently to health literacy and should inform the development and testing of vaping prevention messages aimed at strengthening adolescents’ ability to critically appraise health risks.

## Introduction

E-cigarettes were promoted as a less harmful alternative to conventional cigarettes when the entered the global markets around 2006-2007. However, their use has since emerged as a growing public health concern worldwide (1, 2). The evidence showing negative health effects of vaping is increasing. Strong evidence indicates that young non-smokers who use e-cigarettes are more likely to initiate cigarette smoking compared to those who do not use them, suggesting that vaping may contribute to nicotine dependence among a new generation of young users (3, 4).

Beyond nicotine exposure, vaping involves inhalation of numerous chemicals originating from the e-liquids, chemical reactions occurring during heating, and substances leaked from the device itself. Exposure to these chemical substances have been associated with adverse effects on the nervous system, cardiovascular and respiratory systems, as well as carcinogenic potential and DNA damage (3).

Nevertheless, the evidence base is characterized by considerable uncertainty. The long-term health consequences of vaping remain poorly studied, and understood, and research is complicated by variety of products. Risks vary according to device characteristics, e-liquid composition, patterns of use, and individual susceptibility, and many chemical profiles and toxicology studies have failed to draw clear conclusions due to variable analytical procedures and inconsistent findings (5, 6).

Moreover, much of the existing evidence is derived from observational studies, limiting the ability to establish causal relationships (7). These uncertainties complicates risk communication, particularly among adolescents, for whom guidance from domain expert and professionals’ may be crucial in identifying key knowledge and identify the most important concerns to support in informed decision-making.

While an expert’s consensus studies regarding health effects of vaping and e-cigarettes and recommendations for prevention exist (8), research into experts’ and professionals’ views on what adolescents’ need to know to make informed decisions regarding the risk remains limited.

Health communication research has increasingly focused on developing and evaluating prevention messages aimed at discouraging vaping among adolescents (9). However, the existing health communication literature remains heavily oriented toward audience-centred approaches, particularly studies reporting on how adolescents interpret, perceive, and respond to vaping prevention messages (9–11). According to the mental model’s approach to risk communication (12) both the perspectives of the target audience and experts’ knowledge are essential for developing effective evidence-based messages. Experts can outline what they deem important knowledge to make informed health decisions, and point to complexities, uncertainties, and their mental models of causal mechanisms that ensure a comprehensive understanding of the risks (12). This represents a significant gap in the literature, given that expert knowledge is particularly indispensable when the scientific evidence base is new, heterogeneous, and rapidly evolving, as is the case with the research focusing on vaping (12, 13). This study addresses this gap by exploring the following research question: what key categories of knowledge and understanding do professionals and experts perceive as essential for supporting adolescence in making informed health choices about vaping risk?

## Method

This study is a qualitative study, employing semi-structured interviews with Norwegian professionals and experts from medical research, drug science, and public health, along with professionals who work directly with adolescent. The study is guided by the mental model’s approach to risk communication, which provides a structured procedure for identifying decision-relevant information that can be incorporated into communication interventions (12).

### Participants and sampling strategy

Knowledge regarding health risks associated with vaping involves a broad range of interprofessional expertise across multiple levels of society. We purposively sampled 12 professionals and experts, six men and six women, representing diverse forms of knowledge relevant to vaping risk and prevention among adolescents. Participants were identified and recruited by invitation from members of the research team (SHB, KS or TMS). Recruitment continued until sufficient variation was achieved within the purposive sample and the study was considered to have adequate information power (14).

All experts had substantial expertise in e-cigarettes, and all professionals were engaged in e-cigarette prevention through their clinical or public health practice. The interviews took place between spring 2025 and fall 2026, and the knowledge being emphasised, and the sub-themes that emerged are formed according to the time they are stated in.

The participants collectively contributed with perspectives from different system levels (municipal, regional, and national), see Table 1 for sample characteristics.

**Table 1.**
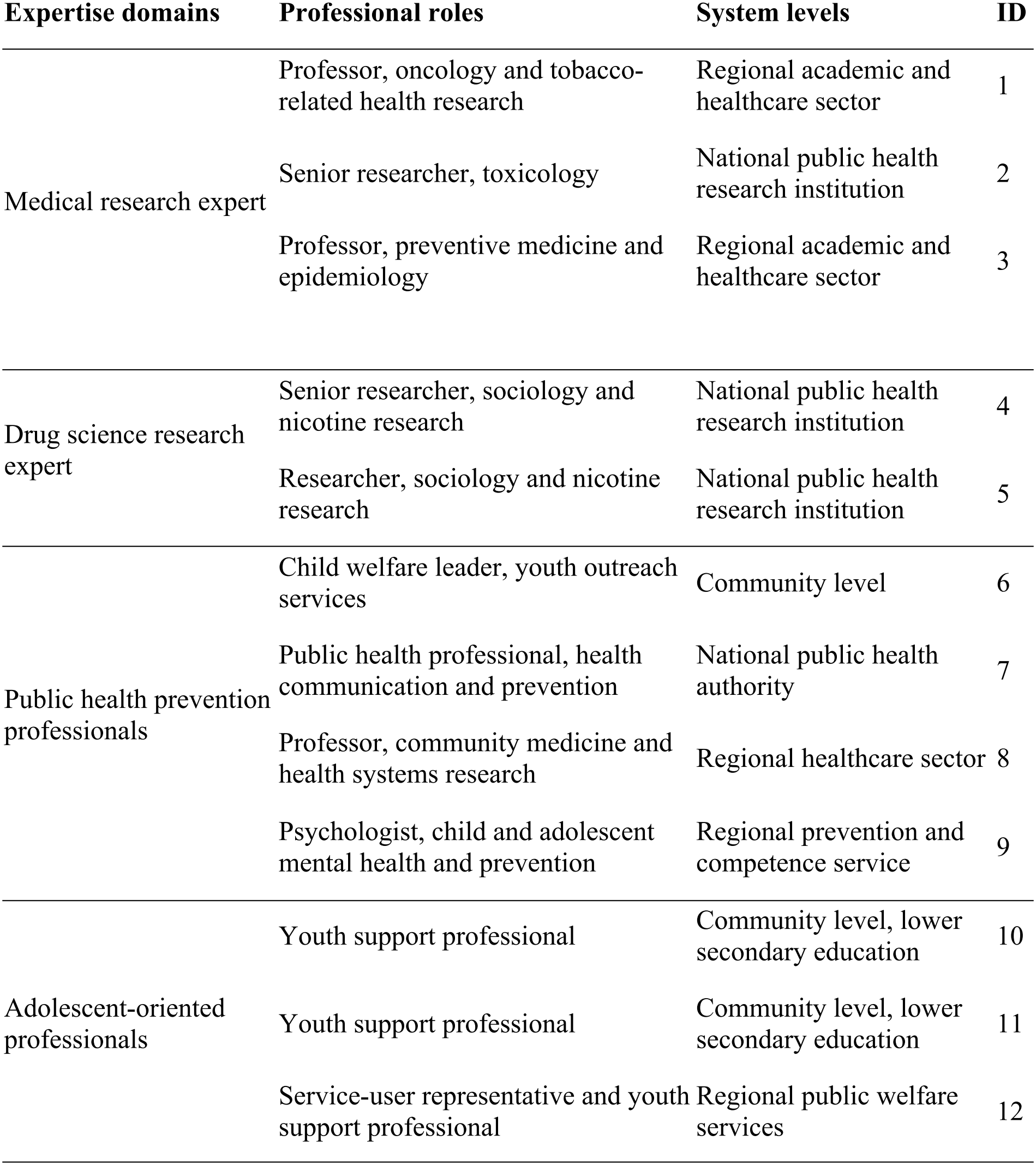
Sample characteristics.

| **Expertise domains** | **Professional roles** | **System levels** | **ID** |
|---|---|---|---|
| Medical research expert | Professor, oncology and tobacco-related health research | Regional academic and healthcare sector | 1 |
|  | Senior researcher, toxicology | National public health research institution | 2 |
|  | Professor, preventive medicine and epidemiology | Regional academic and healthcare sector | 3 |
| Drug science research expert | Senior researcher, sociology and nicotine research | National public health research institution | 4 |
|  | Researcher, sociology and nicotine research | National public health research institution | 5 |
| Public health prevention professionals | Child welfare leader, youth outreach services | Community level | 6 |
|  | Public health professional, health communication and prevention | National public health authority | 7 |
|  | Professor, community medicine and health systems research | Regional healthcare sector | 8 |
|  | Psychologist, child and adolescent mental health and prevention | Regional prevention and competence service | 9 |
| Adolescent-oriented professionals | Youth support professional | Community level, lower secondary education | 10 |
|  | Youth support professional | Community level, lower secondary education | 11 |
|  | Service-user representative and youth support professional | Regional public welfare services | 12 |

### Interviews

A semi-structured interview guide was developed to explore expert perceptions on health risks associated with vaping and key knowledge and understanding of vaping health risks (see appendix 1).

All interviews were conducted by SHB. Follow up-probes were non-directive and preliminary interpretations were discussed with co-authors (KS and KBB). Nine interviews were conducted via the digital video-conferencing platform Teams, and three were conducted in person. Interviews lasted on average 55 minutes (range 43-90 minutes). All interviews were audio-recorded and transcribed verbatim using the *Nettskjema Dictaphone* mobile application, a secure GDPR-compliant tool for data collection. Nettskjema automatically generated transcripts using an OpenAI speech-to-text model, and SHB validated all transcripts against the original audio files.

The project was registered with the Norwegian Agency for Shared Services in Education and Research (SIKT) for assessment of data management and handling of personal data in research projects (Ref. 222521). All participants provided written, voluntary, and informed consent through Nettskjema.

### Context

This study was conducted in Norway, where it is prohibited to sell nicotine-containing e-liquids in domestic retail outlets. Vaping devices themselves are legally available in selected shops for individuals aged 18 and older. Flavours other than tobacco are not permitted in e-cigarettes or e-liquids. Vaping is banned in all locations where smoking is already prohibited, and this applies to both nicotine and non-nicotine e-cigarettes.

The proportion of Norwegian adolescents aged 13–18 years who use e-cigarettes weekly or daily has increased from 2% in 2021 to 8% in the period 2023–2025. The proportion reporting any use (daily or occasional) increased from 3% in 2021 to 17% in 2022 (16).

### Analysis

The expert interview transcripts were coded inductively and analysed using a qualitative thematic analysis (15). The unit of analysis was *key knowledge and understanding* adolescents need to have regarding vaping health risks.

The analysis followed the six phases of systematic thematic analysis outlined by Braun and Clark (15). Interviewer SHB discussed initial impressions with KS, KBB and BES who read the transcripts and noted their first impressions (phase 1). SHB assigned initial codes to gain a preliminary understanding of the material. The initial coding was extracted into a Word file (phase 2), and a coding hierarchy with three levels of headings was developed to identify meaningful patterns, candidate themes, and hierarchical relationships between themes (phase 3). All co-authors reviewed the preliminary thematic structure in two workshops and online meetings, where the relevance of the findings for developing a health communication video-intervention was discussed. The themes were checked against the coded data and the transcripts (phase 4). The themes were further refined and clarified to produce coherent and analytically robust theme labels (phase 5). The final phase (phase 6) involved writing the manuscript, selecting illustrative extracts, and collectively written feedback from the co-authors.

## Results

The initial impression of the data displayed that the content of communication was inseparable from how vaping-related risks should be communicated to adolescents. These reflections did not constitute a separate analytic theme but represented a cross-cutting perspective that relates to all categories of knowledge described below.

Across disciplines, experts emphasised that communication should be balanced, evidence-based, and non-sensationalised. Many expressed concern that fear appeals, exaggerated claims, or moralising messages may undermine credibility and reduce adolescents’ willingness to process the information, and that it could have contradictive effects.

Participants from national public health institutions particularly emphasised the importance of communicating well-established evidence to maintain public trust, as illustrated by the National Directorate of Health professional “*Our role is to remain a trustworthy, sober communicator. Maintaining trust is one of the most important things we do*” (7). This led them toward evidence-based messages, which often did not include communicating the uncertainties in the field.

The experts and the professionals simultaneously recognised adolescents’ need to understand uncertainties related to existing knowledge, products or the limits of science, when making informed health decisions. However, they reflected upon the risk of losing credibility by communicating different types of uncertainty regarding e-cigarettes.

The experts further noted that they were not necessarily the most effective messengers for reaching adolescents directly. Instead, they highlighted the value of peer-to-peer and parent communication along with trusted adults in schools who could facilitate dialogue and encourage adolescents to reflect on their own experiences, beliefs, and decisions related to vaping.

The findings identified four themes: four categories of knowledge and understanding experts and professionals considered necessary for informed decision-making regarding vaping: the *well-established facts of vaping related health risks*, *the complexities of vaping-related health risks*, *the uncertainties of vaping-related health risks* and *the appropriate reference points for interpreting vaping-related health risks*. See table 2 for an overview of themes and subthemes.

**Table 2.** Experts’ and professionals’ description of categories of knowledge and understanding needed to take informed decisions regarding vaping-related health risks.

| **Themes** | The well-established facts of vaping-related health risks | The complexities of vaping-related health risks | The uncertainties of vaping- related health risks | The appropriate reference points for interpreting vaping- related health risks |
|---|---|---|---|---|
| **Subthemes** | Nicotine dependency | Health risk related to the use of the vapor | Scientific uncertainty | The comparation is not smoking, but no use of e-cigarettes |
|  | Immediate effects on the respiratory system | Individual biological sensitivity | Ambiguity-related uncertainty | Framing what adolescence gain from non-use |
|  |  | Risk related to inhaling flavouring agents | Product-composition uncertainty |  |

### The well-established facts regarding vaping-related health risks

The professionals and experts held that it was essential to have knowledge regarding the *well-established facts*, which they regarded as well supported by current knowledge of vaping-related health risks, specifically focusing on the concepts: *nicotine dependency* and the *immediate effects on the respiratory system*.

### Nicotine dependency

Nicotine dependency was highlighted as a central concept across experts’ accounts. The campaign leader of a national nicotine campaign explained that nicotine dependence became the core theme of the 2024 national campaign by the Norwegian Directorate of Health “Generation Free”, which framed nicotine addiction negatively while presenting freedom from dependency in a positive light, as this is the area with the strongest evidence related to nicotine products, including vaping (ID: 7). The campaign leader reflected on the constraints involved in selecting key messages. As a National public health authority, they adhere closely to well-established scientific evidence and to maintain public trust. She explained:

“*We are a bit more cautious about how harmful we say it is [vaping], because we don’t know. We believe it may be quite harmful, but we don’t have documentation on how harmful it is. What we do have documentation for is that it is highly addictive. So that is the safest ground to stand on when highlighting what we actually know* (ID: 7).

Medical and drug science experts further emphasized that the key concept adolescents need to understand is that nicotine dependence often leads to poly-tobacco use, which is more concerning than vaping. Consequently, key messages should highlight that nicotine dependence increases susceptibility to trying other, potentially more harmful nicotine products (ID: 1, 5, 2), and raises the likelihood of cigarette smoking – a behaviour that, as the lung cancer expert noted, represents one of the few exposures for which a well-established causal relationship with cancer, specifically lung cancer, can be stated with certainty (ID: 1).

The community psychology expert emphasized the importance of communicating both the psychological and biological aspects of dependence to support messages that facilitate not merely informed choices, but also behavioral change. She noted that adolescents rarely reflect on when occasional vape transitions to addiction. Dependence, she argued, is not merely biological, but also a psychological process. Accordingly, she proposed the following key message: *“Addiction begins the moment you’re no longer able to cope with everyday emotions”* (ID: 9). She further explained that adolescents need to understand that while vaping may temporarily blunt emotional discomfort, nicotine dependence—beyond its biological effects—reinforces reliance on vaping by interfering with the brain’s reward system, thereby promoting the use of vaping as a means of emotional regulation (ID: 9).

### Immediate effects on the respiratory system

Several of the professionals and experts emphasized that the immediate effects of nicotine vaping on the respiratory system are well-established and important to communicate to adolescents (ID: 2, 5, 12). According to the drug science expert and the toxicologist, adolescents need to know that nicotine vaping can trigger a range of acute physiological responses in the airways (ID: 2, 5), including:

“…*bronchoconstriction, a weakened cough reflex, impaired mucociliary clearance, and inflammation. These effects, in turn, may reduce the body’s ability to defend itself against bacterial and viral infections”* (ID: 2).

The drug science and medical experts highlighted that vaping has measurable impacts on lung function even in the short term.

### The complexities of vaping-related health risks

Several experts emphasized that enabling adolescents to make informed decisions about vaping requires to have a more comprehensive overview of the health risks regarding vaping, which involves understanding *complexities*. The health risks are non-linear and depending on the interaction between the product, use of the product and individual sensitivity and they perceived the concepts *the health risk related to the use of the vapor*, *individual biological sensitivity* and *the risk relates to inhaling flavouring agents* as important knowledge (ID: 1,4, 2).

#### Health risk related to the use of the vapor

The medical and drug science experts noted that the type of e-cigarette used, the duration and intensity of use impact health risk, and manipulating the vape devices, such as altering temperature settings or adding new ingredients, may increase health risks (ID: 1,4, 2). The toxicologist explained that heating the liquid in the e-cigarette can generate additional harmful degradation products, including volatile organic compounds such as formaldehyde, acrolein, and acetaldehyde. He cautioned that experimenting with device settings may enhance the formation and inhalation of these substances (ID: 2). Similarly, the drug science expert referenced the outbreak of e-cigarette or vaping product use associated lung injury (EVALI), in which cannabis oil was mixed with vitamin E acetate. This form of adulteration caused acute lung injury, thousands of hospitalizations, and multiple deaths, illustrating how the manipulating the vape devices with uncontrolled ingredients can have severe health consequences (ID: 4).

#### Individual biological sensitivity

The lung-cancer expert and the toxicologist stressed the importance of comprehending individual vulnerability. Genetic and biological differences can influence how individuals process chemical compounds, potentially shaping health outcomes (ID: 1, 2). The lung cancer expert noted that, just as people differ in their reactions to allergens like pollen, adolescents may vary widely in how their bodies react to foreign chemicals, some people may tolerate them, while others may not. He explained that when numerous chemical substances are inhaled multiple times, “*you are essentially taking more lottery tickets for something to go wrong.”* (ID: 1).

#### Risk related to inhaling flavouring agents

Medical and drug science experts further emphasized that inhaling flavouring agents is not the same as ingesting them (ID: 4, 1). Furthermore, while many flavourings are considered safe in food, heating them may create new, unstudied, and potentially toxic compounds (ID: 2). The lung cancer expert explained that some flavour variants, such as cinnamon and cardamom, may be more harmful when inhaled because the lungs lack the filtration systems as of the digestive organs and provide direct chemical exposure to the bloodstream through a single thin cell layer (ID: 1), he further explained: *“When you inhale something, however, it travels down the main airways, which become increasingly fine and branched until you reach the alveoli, and finally a cell called a pneumocyte, a very thin cell that is thin precisely so that oxygen can enter and carbon dioxide can leave. So, the filtering becomes finer and finer all the way out to the alveoli, at the very edge of the lungs. If you really want to emphasize the vulnerability of the lungs, there is essentially direct contact between air and blood there. You do not really have that anywhere else in the body» (*ID: 1).

Communicating the complexity of health risks associated with vaping involves helping adolescents understand that these risks are variable, cumulative and in some cases irreversible and unpredictable.

### The uncertainties of vaping-related health risks

Several experts emphasised that informed decision-making about vaping requires adolescents to understand not only what is known about vaping-related health risks, but also the limits of current knowledge. They highlighted that important *uncertainties* remain regarding the products, their contents, and their long-term adverse health effects. Understanding these uncertainties was considered essential for developing a more nuanced and realistic perception of risk. Three types of uncertainty emerged in the experts’ accounts: *scientific uncertainty* (what is not yet known), *ambiguity-related uncertainty* (where evidence remains incomplete or unclear), and *product-composition uncertainty* (uncertainties related to unregulated or illegal products).

#### Scientific uncertainty

Scientific uncertainty relates to the large number of chemicals whose health effects remain unknown, “the unknown unknowns”. The toxicologist emphasised that a major challenge in communicating vaping-related health risks to adolescents is the sheer unknown scope of chemical exposure involved. He explained that analyses had identified 1,585 chemical substances associated with e-cigarettes, including 1,301 ingredients reported by manufacturers and 284 compounds detected in vape emissions, many of which are carcinogenic, mutagenic, or capable of causing chronic toxicity. Although not all e-cigarettes contain all identified chemicals, adolescents are still inhaling many compounds capable of harming the respiratory system, including known carcinogens such as formaldehyde, even though the exact risk level for disease development remains unknown. Moreover, the heating of flavouring agents heating may create new, and potentially toxic compounds that is unstudied. The toxicologist expert raised concern over the fact that adolescents as young as 13-year-old where *“inhaling a soup of different substances*…*we still know nothing about”,* and the fact that flavouring agents are intentionally designed to appeal to adolescents, despite limited knowledge about the risks of inhaling them when heated (ID: 2).

#### Ambiguity-related uncertainty

Ambiguity-related uncertainty relates to incomplete evidence regarding the long-term effects of vaping and potential cancer development. While there is consensus that vaping has harmful health effects, long-term consequences remain unclear because products are relatively new, heterogeneous, and continually evolving, as stated by the toxicologist:

*You do not see people developing cancer from it, but at the same time, when you make an overall assessment of the toxicology, animal studies, and cell studies, you can see effects that would be associated with cancer development. Whether those effects are substantial enough to have an impact from a public health perspective, however, we simply do not know”* (ID: 2)

The variety of devices makes it almost impossible to make statements that apply to vaping in general, and it also complicates experimental research, as an e-cigarette is not a unified product category (ID: 1, 2, 7). The toxicologist further explained that while cell studies and animal studies show effects associated with cancer development and vaping, human studies have yet to establish a causal link. Any population-level impact would likely depend on what substances are vaped, how much and how long individuals vape, and at what age they begin, which again is difficult to study in experimental settings (ID: 2). The message to adolescents is to *warrant caution*, because we don’t know enough about long-term consequences and cancer development (ID: 1, 2, 4, 7).

#### Product-composition uncertainty

Experts underscored that a major health risk for adolescents stems from product-composition uncertainty—not knowing what a vape contains or how it was produced (ID: 4,7). Many e-cigarettes have not undergone any form of quality control, leaving adolescents unaware of what they are inhaling, a lack of certainty that governmental health institutions also share (ID: 4,7), as illustrated by the professionals from the Norwegian Directorate of Health:

*What concerns us most is that there are so many unregulated products out there that may contain substances that are genuinely harmful, but we just don’t know* (ID: 7).

They also highlighted the broader illicit supply chains and unregulated social-media sales, emphasizing that many young people and parents do not realize these products are illegal or that their contents are unknown (ID: 4, 7, 11). Several experts further noted that many devices and e-liquids have not been subject to safety testing, meaning that adolescents may inhale additives that are considered acceptable in food but potentially harmful when inhaled (ID: 7, 4, 2). As one drug science expert formulated a key message to communicate: *“When you buy an illegally imported vape, you are buying an unregulated product… Are you willing to take that risk?” (*ID: 4).

The public health expert from the Norwegian Directorate of Health pointed out that these substances—and the uncertainties surrounding their health risks—are unfamiliar to adolescents, emphasizing that the message *“you are not just vaping water”* must be communicated clearly to counter this common misconception (ID: 7).

Communicating uncertainty entails addressing scientific, evidential, and product-related unknowns to support informed and cautious decision-making among adolescents by correcting misunderstandings and fostering critical reflection amid incomplete evidence.

### The appropriate reference points for interpreting vaping-related health risks

Experts noted that informed decisions about vaping depend not only on what adolescents know about health risks, but also on the reference points they use to interpret this knowledge. Across disciplines, experts expressed concerns that adolescents frequently evaluate vaping in comparison to conventional cigarette smoking. Because smoking is widely recognised as highly harmful, this comparison may unintentionally make vaping appear relatively harmless or acceptable. The experts therefore emphasised the importance of providing adolescents with more appropriate reference points for evaluating vaping-related risks, focusing on the concepts that *the comparison is not smoking* and *what can be gained from non-use*.

#### The comparison is not smoking, but no use of e-cigarettes

According to the drug science expert, a new reference points that help adolescents understand that the truly healthy alternative is not vaping but avoiding all nicotine products altogether. He explained:

*“There is nothing as dangerous as smoking, it is said. And if we compare vaping to smoking—which is far worse—adolescents may misunderstand this and believe that vaping is risk-free simply because it is being compared to something more harmful”* (ID: 4).

He further stressed that prevention messages should avoid presenting vaping in direct comparison with cigarettes, as this may encourage adolescents to choose between two harmful options rather than recognising non-use as the preferred baseline (ID: 4). Moreover, highlighting the risk framings of vaping may have unintended consequences if adolescents interpret such messages as implicit encouragement to choose cigarettes instead. To counter this, the drug science expert argued that communication should clearly convey that the appropriate comparison is not vaping versus smoking but vaping versus breathing clean air, that nothing other than clean air should be inhaled to the lungs (ID: 4).

#### Framing what adolescence gain from non-use

Both the drug science expert and the youth-support professionals highlighted the importance of promoting the positive value of a lifestyle free from addictive substances such as nicotine and alcohol. They underscored that adolescents often respond well to messages that promote the benefits of a healthy lifestyle—including physical activity, balanced nutrition, rest, and overall wellbeing—rather than messages that focus solely on harm (ID: 5, 6, 12), as explained by one of the youth-support professional*: “These days, I tell young people that there is nothing cool about either alcohol or vaping, or snus.... It is so much better to exercise and get a natural high from life”.* (ID: 12)

The new reference points of a healthy lifestyle help adolescents better envision what they stand to gain from non-use, rather than focusing solely on what they risk through use.

## Discussion

This qualitative interview study describes different experts’ and professionals’ views on what adolescents need to know to make informed decisions regarding vaping-related health risks. Grounded in this empirical evidence, we identified four categories of knowledge necessary for informed decision-making about vaping health risks: the well-established facts, the complexities, the uncertainties, and the reference points.

As the evidence base on vaping-related harms continues to develop, the content of these four categories and the specific messages associated with them will likely change over time. Accordingly, this discussion does not focus on evaluating the evidence presented by the experts and professionals. Rather, it examines the contribution of these knowledge categories to the field of health communication and their potential value for use in communicating vaping-related health risks to adolescents.

### The simple, the nuanced or the uncertainty-based knowledge

The ability to use information relevant to health and make informed decisions, a central in the health literacy concept. In a comprehensive definition drawing on the essence in the literature, Sørensen et al. (17) define health literacy as “linked to literacy and entails people’s knowledge, motivation and competences to access, understand, appraise, and apply health information in order to make judgments and take decisions in everyday life concerning healthcare, disease prevention and health promotion to maintain or improve quality of life during the life course” (17, p. 3).

The different categories of knowledge identified in this study, may have different functions in gaining a fuller mental model of the risk and supporting informed decision making as they support different dimensions of health literacy development (17, 18). Foundational understanding of information requires separate skills than using the information, and critically appraise the information (18). In line with health literacy development, it’s reasonable to assume that messages focused on simple messages and the well-established facts may help adolescents understand basic health knowledge, whereas messages addressing complexity, uncertainty or changing the reference point, may require more advanced forms of health literacy, including critical appraisal and evaluative skills (18).

For example, experts highlighted that adolescents need to have knowledge regarding their actual exposure when vaping. Unlike cigarette smoking, where consumption can be roughly estimated by the number of cigarettes smoked, vaping lacks a straightforward physical reference point when it comes to the amount inhaled. The amount of nicotine and aerosol inhaled depends on multiple factors, including device characteristics, nicotine concentration, vaping behaviour, and frequency of use. Understanding such complexities requires adolescents to move beyond simple factual knowledge and develop more advanced health literacy skills. This includes the ability to assess and integrate knowledge, which allows them to reflect on how product characteristics and individual behaviour interact to influence risk. In this way, communication about vaping exposure may require critical health literacy, and depending on how these messages are communicated, such topics may also support the development of critical health literacy (17,18). In contrast, learning that vaping nicotine-containing products can lead to nicotine addiction involves communicating a well-established fact and does not necessarily require critical appraisal of complexities or uncertainties.

Interestingly, nicotine addiction is the most common theme in vaping prevention messages targeting young people (19). However, a systematic review of health messaging strategies for vaping prevention found that although addiction-focused messages generate higher perceived message effectiveness than messages concerning flavours or the tobacco industry, messages addressing physical health consequences, such as lung damage or effects on brain development, tend to be more effective overall (9). Communicating risks related to long-term effects on the lungs or brain often involves a greater degree of complexity and uncertainty than communicating the well-established relationship between nicotine use and addiction. The literature indicates that adolescents are not merely interested in basic knowledge about vaping; they are also interested in more complex and uncertainty-related topics, such as the long-term health consequences of vaping (9).

The mental model’s approach to risk communication offers a relevant framework for understanding this process. According to this approach, communication should be based on what people need to know to make informed decisions, while also taking into account what they already know and where important knowledge gaps exist. As such, effective information moves beyond what individuals already know, but what experts assumes is vital for them to know to protect themselves from the risk (20). In this framework, experts contribute with knowledge regarding the normative aspects of informed decision-making, whereas members of the target group provide insight into their existing beliefs and understandings. If adolescents already possess basic knowledge about vaping and its association with nicotine addiction, communication strategies should according to the mental model’s approach, aim to further develop their mental models by improving their understanding of the complexities and uncertainties surrounding vaping risks. Moreover, if public health campaigns focus too narrowly on nicotine addiction, other aspects that may be important for informed decision-making about vaping could be overlooked.

### To address or not to address the uncertainty

Through the analysis, three analytically distinct forms of uncertainty were identified and conceptualised: scientific uncertainty, ambiguity-related uncertainty, and product-composition uncertainty. The concept “scientific uncertainty” corresponds to what Gustafson and Rice (21) describe as scientific uncertainty and what risk researchers have referred to as the “unknown unknowns.” This form of uncertainty reflects limitations in current scientific knowledge and acknowledges that future evidence may alter present understanding of vaping-related risks. “Ambiguity-related uncertainty” resembles Han et al.’s (22) concept of ambiguity, which arises when evidence is incomplete, conflicting, or difficult to interpret. In contrast, “product-composition uncertainty” reflects uncertainty about the exposure itself, including the ingredients and characteristics of unregulated or illicit vaping products, and is closely related to what risk assessment literature describes as exposure or source uncertainty (23).

These three forms of uncertainty may contribute differently to informed decision-making and to the development of richer mental models of vaping-related risks but may also have different implications for health communication. The experts in the present study were generally reluctant to communicate uncertainty. However, the available evidence suggests that communicating scientific uncertainty are not associated with negative outcomes regarding trust, but instead are associated with increased trustworthiness, particularly when uncertainty is presented as an inherent feature of scientific knowledge (21). Product-composition uncertainty relates to the exposure itself rather than uncertainty in the evidence base. Research on risk perception suggests that hazards are often perceived as more concerning when they are viewed as unknown, unpredictable, or beyond individual control, thereby strengthening risk perceptions and precautionary responses, supporting that such messages may increase risk perception (24). However, ambiguity-related uncertainty may have different effects, as incomplete or conflicting evidence can increase perceived risk, confusion, and decision uncertainty (21, 22). Existing research have studied the effect of different themes regarding vaping risk, and individual differences in uncertainty tolerance (9), however, little is known about how different types of uncertainty influence perceived message effectiveness. A study of Australian adolescents by Trigg et al. (X) found that messages centred on the theme *“Do you know what you are vaping?”* prompted reflections on uncertainty related to personal health risks, but did not motivate participants to quit vaping. More research is needed to examine different types of uncertainty and their effects on adolescents who are non-vapers, as this population represents a different target group from adolescents who are already addicted to vaping (9). The categories identified in this study may inform future studies, separating between different types of uncertainty in future effect testing of messages for informed decision-making in relation to health risks.

### Reference points as a category of knowledge

The results display the fourth category of knowledge as the reference points, which relates not merely to the content and facts, but having the correct reference point and framing of the messages, to interpret the facts.

Having the correct reference point is founded on Tversky and Kahneman’s (25) concept of anchoring bias, which refers to people’s tendency to interpret new information in relation to an existing reference point, even when that reference point may not be the most appropriate one (25–26). In the context of tobacco products, cigarettes often function as the default comparison category against which the risks of alternative nicotine products are evaluated (26–27). Prospect theory complements this perspective by suggesting that individuals evaluate risks relative to a reference point rather than in absolute terms (25). This study finds that experts and professional pinpoint having cigarettes as a dominant reference point as a key issue, because this eventually makes vaping-related harms appear less concerning because they are assessed relative to a product widely recognised as highly harmful. The professionals and experts’ further emphasis on breathing clean air and on a healthy, substance-free lifestyle illustrates an attempt to create new reference points for adolescents’ understanding of vaping. Rather than presenting vaping as a less harmful alternative to smoking, the experts proposed that non-use should function as the normative baseline against which vaping is evaluated. In this way, communication shifts the reference point from relative harm reduction toward optimal health and substance-free living.

The perspectives of Kaufman et al. (27) support this framing strategy, and claims that the risks associated with tobacco products may be communicated most effectively by using “no tobacco” as the comparison standard, rather than relying on comparisons between tobacco and nicotine products. Although less attention has been paid to how different reference points influence adolescents’ interpretations of vaping-related risks (9). The systematic review by Wu et al. (9) did not identify empirical studies examining the effects of shifting the comparison from smoking to non-use, tobacco-free living, or nicotine-free living.

Taken together, these findings highlight the need for further research on the role of shifting reference points in vaping prevention communication. Adolescents, like adults, evaluate risks relative to a comparison standard (25–26). An important question for future research is therefore how vaping-related health risks should be communicated including a reference point stating, “compared to what?”. How do risk perceptions change when the reference point shifts from smoking to non-use, or from relative harm to optimal health? Likewise, what happens when messages move from a relative-risk frame to an absolute-health frame? Answering these questions may provide valuable insights for the development of more effective vaping prevention communication strategies.

### Strengths and limitations

This qualitative study followed a purposive sampling strategy to ensure that participants would hold a wide range of expert backgrounds, including both research scientists and practitioners, on different system levels. A larger sample or other fields of expertise might have revealed an even larger breadth of understanding of vaping health risks.

The categories of knowledge identified by this sample of experts and professionals serve as a conceptual framework for further development of vaping prevention messages and research aiming to test different types of knowledge categories and is not intended as an overview of vaping related risk or effective message strategies. The categories may have relevance beyond vaping, but further studies are needed to explore whether they apply across other public health topics.

The study informs the development of vaping-messages but are not to be considered as communication ready messages. To develop messages based on this study, the messages need to be validated against the evidence on health risks of vaping, and the messages needs to be tailored and refined to ensure they are understandable, relevant, and engaging for adolescents. See Appendix 2 for examples of key messages in each knowledge category.

## Conclusion

This study identified four categories of knowledge that experts and professionals considered important for informed decision-making about vaping when communicating health risks among adolescents: well-established facts, complexities, uncertainties, and reference points. The findings suggest that effective risk communication should extend beyond merely communicating established health risks, but also address how risks are shaped by contextual factors, the impact of uncertainty, and how risk should be interpreted through relevant comparison. Through highlighting distinct forms of knowledge, the study contributes to establishing a framework for understanding the information needs of adolescent when communication health risks and improving health literacy.

## Data Availability

The qualitative interview transcripts generated and analysed during this study are not publicly available due to ethical and privacy considerations. Given the small and specialised sample of experts and professionals, participants could potentially be identified through contextual information and their statements, even after removal of direct identifiers. Access to de-identified data (codes and quotes) may be considered upon reasonable request, subject to applicable data protection regulations, ethical requirements, and approval by the responsible research institution.

## Author contributions

SHB conceived the study, collected the data, conducted the interviews, led the analysis, and drafted the manuscript. KS contributed to participant recruitment, data collection, analysis, and manuscript development. KBB contributed to participant recruitment, analysis, and manuscript development. All authors contributed to manuscript revision and critical review and approved the final version of the manuscript.

## Appendix 1

### Interview Guide for Expert Panel: Individual Interviews

This interview is part of research on youth vaping within the Sunne Valg project at the University of Tromsø. You are invited because you have different expertise that is important for informing how we design interventions to prevent youth from starting to vape. There are no right or wrong answers, and I do not have a specific answer I am looking for. Your experiences, assessments, and viewpoints are what matter here.

I will use a Nettskjema app with a dictaphone, which also records audio. You consent to the storage of personal data via Nettskjema. The audio files will be transcribed into text, which will be stored in a password-protected area. Personal data will be anonymized when the study is published. No one other than researchers involved in the project will have access to the collected data. No health information about you will be collected in these interviews.

### Background

Can you introduce yourself, your professional background, and your area of expertise in relation to vaping and health communication?

### Causes

1. Why do youth in Norway vape?

- Are there factors that make some youth more susceptible to starting vaping?
- Social causes
- Psychological causes
- Societal causes
- The significance of legal aspects, regulation

### Risks

1. What are the consequences of vaping for youth?
2. Is youth vaping a significant risk in Norwegian society, or is it a minor risk?

### Cause-Effect

3. What is it about e-cigarettes that makes them harmful to health?
4. Can you explain how e-cigarettes cause harm?

### Key Messages

5. What is important to communicate to prevent youth from starting to vape?
6. What measures are important to prevent youth from starting to vape?

### Communication Form

7. What form should communication take when aimed at youth to prevent vaping?

- Which channels (social media, posters, news reports…)?
- What form (e.g., narrative style or facts, emotional or negative valence (focus on risk or focus on help and support))?
- How to reach out?

**Finally**, is there anything we haven’t discussed related to communication aimed at youth and vaping?

## Appendix 2

### Key messages

Each category of knowledge is exemplified with accompanying key messages based on the expert and professionals interviewed and are formulated by the authors. The messages should be considered as examples of how to further operationalise the knowledge categories.

Key categories of knowledge and accompanying messages to communicate

| **Category of knowledge** | **Key messages** |
|---|---|
| The well-established facts: what is known | Nicotine causes addiction<br>Nicotine addiction can make you more likely to try other, more harmful nicotine products<br>Vaping leads to addiction and increases the likelihood of smoking, which is a well-established cause of lung cancer<br>Addiction begins the moment you can no longer cope with your everyday emotions<br>Addiction interferes with the brain’s reward system<br>Vaping has immediate effects on your airways and may impacts on lung function in the short term, and over time contribute to lung disease |
| The complexities: why the risk is complex | When you vape, thousands of harmful chemical substances interact with your body — and your individual vulnerabilities determine how you react to them.<br>If you increase the temperature, new compounds can form, resulting in additional harmful substances.<br>The health risk depends on what you vape, the type of e-cigarette you use, how long you vape, and your personal sensitivity.<br>Inhaling flavoured liquids is not the same as eating them. |
| The uncertainties: what we don’t know | You are inhaling a mixture of many different chemical substances — some harmful, both carcinogenic and non-carcinogenic — and many of them we still know nothing about<br>When you buy an illegally imported vape liquids, you are buying an unregulated product, and no one knows what it may do to your health. Are you willing to take that risk?<br>It’s not just steam and clean air in an e-cigarette<br>Don’t accept anything when you don’t know what it is<br>Vaping has harmful health effects, but we still don’t know enough about the long-term consequences or its potential role in cancer development |
| The reference point: how risk should be assessed | Vaping is no better than smoking cigarettes. The best choice is to avoid all nicotine products<br>You shouldn’t inhale anything other than clean air into your lungs<br>A healthy and balanced lifestyle is one without nicotine, supported by good nutrition and regular physical activity<br>It’s better to seek natural sources of pleasure |

